# Nasal high-frequency oscillatory ventilation versus nasal intermittent mandatory ventilation as primary respiratory support in preterm neonates with respiratory distress syndrome (NOV-RDS): protocol for a single-centre, open-label, non-inferiority randomised controlled trial

**DOI:** 10.64898/2026.12.26.26371477

**Authors:** Hafsah Naz, Ali Shabbir Hussain, Arjumand Rizvi, Noorulain Haris, Musa Salar, Hashim Salar

**Author notes:** Correspondence to: Ali Shabbir Hussain, Department of Neonatal Pediatrics, Aga Khan University Hospital, Stadium Road, PO Box 3500 Karachi 74800, Pakistan, Hashim Salar (MBBS-in-training), Medical College, Aga Khan University, Karachi, Pakistan.

## Abstract

**Introduction:** Nasal high-frequency oscillatory ventilation (nHFOV) and nasal intermittent mandatory ventilation (NIMV) are used to avoid intubation in preterm neonates with respiratory distress syndrome (RDS). Each appears to reduce treatment failure versus continuous positive airway pressure, but they have rarely been compared directly as primary support. NOV-RDS will test whether nHFOV is non-inferior to NIMV.

**Methods and analysis:** This is a single-centre, open-label, parallel-group, non-inferiority randomised controlled trial at a tertiary neonatal intensive care unit in Karachi, Pakistan. We will enrol 158 neonates of 28+0 to 36+0 weeks’ gestation with clinical and radiological RDS needing NIMV-level support within 6 hours of birth. Participants are randomised 1:1 to nHFOV or NIMV, stratified by gestational age, using sealed opaque envelopes. The primary outcome is treatment failure: invasive mechanical ventilation within 72 hours of randomisation for prespecified criteria. Secondary outcomes are bronchopulmonary dysplasia at 36 weeks’ postmenstrual age, severe intraventricular haemorrhage and retinopathy of prematurity requiring treatment. nHFOV will be declared non-inferior if the upper limit of the two-sided 95% CI for the risk difference (nHFOV minus NIMV) is below 15 percentage points in both intention-to-treat and per-protocol analyses. An independent data and safety monitoring board will review safety after 25%, 50% and 75% of enrolment.

**Ethics and dissemination:** The Aga Khan University Ethical Review Committee approved the trial (project 13551). Parents or legal guardians give written informed consent before randomisation. Results will be submitted to a peer-reviewed journal whatever the findings, and reported on the trial registry.

**Trial registration number:** NCT07837141 (ClinicalTrials.gov).

**Key messages:** *What is already known on this topic:* nHFOV and NIMV both appear to reduce treatment failure compared with continuous positive airway pressure in preterm neonates with respiratory distress syndrome, but direct comparisons of the two as primary support are few, small and of low certainty.

*What this study hopes to add:* NOV-RDS will estimate the difference in treatment failure within 72 hours between nHFOV and NIMV, and test whether nHFOV is worse by less than a prespecified margin of 15 percentage points.

*How this study might affect research, practice or policy:* The findings could support a shared protocol for choosing primary respiratory support in units where the choice now depends on clinician preference, including in low-income and middle-income countries.

## Introduction

Respiratory distress syndrome (RDS) results from surfactant deficiency and structural immaturity of the preterm lung. European guidelines advise non-invasive respiratory support where possible, so that preterm infants avoid intubation and the lung injury that can follow it.[1] In infants born before 32 weeks’ gestation, starting nasal continuous positive airway pressure (CPAP) instead of intubating lowered the combined risk of death or bronchopulmonary dysplasia (BPD) (relative risk (RR) 0.90, 95% CI 0.83 to 0.98).[2] CPAP still fails in some infants, and modes that offer more support are increasingly studied.

Nasal intermittent mandatory ventilation (NIMV), also called nasal intermittent positive pressure ventilation (NIPPV), adds intermittent breaths to a positive end-expiratory pressure (PEEP).[3] In a Cochrane review of 17 trials (1958 infants), early NIPPV reduced respiratory failure compared with CPAP (RR 0.65, 95% CI 0.54 to 0.78).[4] Nasal high-frequency oscillatory ventilation (nHFOV) superimposes rapid pressure oscillations on a continuous distending pressure and can aid carbon dioxide clearance without needing to be synchronised with the infant’s breaths.[5, 6] In a meta-analysis of four trials (570 infants), fewer infants were intubated with nHFOV than with CPAP (RR 0.44, 95% CI 0.29 to 0.67).[7] Individual trials are less consistent. A multicentre trial of 302 infants found no significant difference in treatment failure (9.9% with nHFOV, 17.3% with CPAP),[8] and a non-inferiority trial of 142 infants born at 30 weeks or later found the same failure rate, 4.2%, in both groups.[9]

It is less clear whether nHFOV is an acceptable alternative to NIMV. A 2025 Cochrane network meta-analysis of 61 studies judged the evidence on primary non-invasive modes to be of low or very low certainty,[10] and a 2026 review called for head-to-head trials of nHFOV and NIPPV as primary support.[11] The direct evidence is limited. In an Indian trial of 40 preterm infants in whom CPAP had failed, 40% of those given nHFOV and 45% of those given NIMV needed mechanical ventilation within 7 days.[12] In a Pakistani trial of 48 infants with moderate to severe RDS, 11 of 24 (46%) given nHFOV and 6 of 24 (25%) given NIPPV were ventilated within 7 days (p=0.13).[13] After extubation, a trial of 1440 infants found that both modes reduced reintubation compared with CPAP.[14] None of these trials establishes whether nHFOV and NIMV are similarly effective as first-line support.

Our unit uses both modes for RDS. The choice depends on the clinician, because no institutional protocol exists. A non-inferiority design suits this question: NIMV is an established active comparator, and nHFOV could aid lung recruitment and carbon dioxide clearance without synchronisation, although no clinical or practical advantage over NIMV has been shown in this population. If nHFOV is not unacceptably worse, units could choose between the modes according to their equipment and expertise.

### Objectives

The primary objective is to determine whether nHFOV is non-inferior to NIMV in the proportion of preterm neonates with RDS who have treatment failure within 72 hours of randomisation. Secondary objectives are to compare BPD, severe intraventricular haemorrhage (IVH) and retinopathy of prematurity (ROP) requiring treatment. We will also compare other clinical and safety outcomes.

## Methods and analysis

### Trial design and setting

NOV-RDS is a prospective, single-centre, open-label, parallel-group, non-inferiority randomised controlled trial with 1:1 allocation. It is being conducted in the level III neonatal intensive care unit (NICU) of the Aga Khan University Hospital, Karachi, Pakistan, a tertiary referral centre that admits inborn and outborn neonates. This report follows the SPIRIT 2025 statement[15]. Recruitment began on 10 November 2026 and is expected to finish in November 2027, with follow-up completed by February 2028. Figure 1 shows the planned flow of participants.

**Figure 1.**
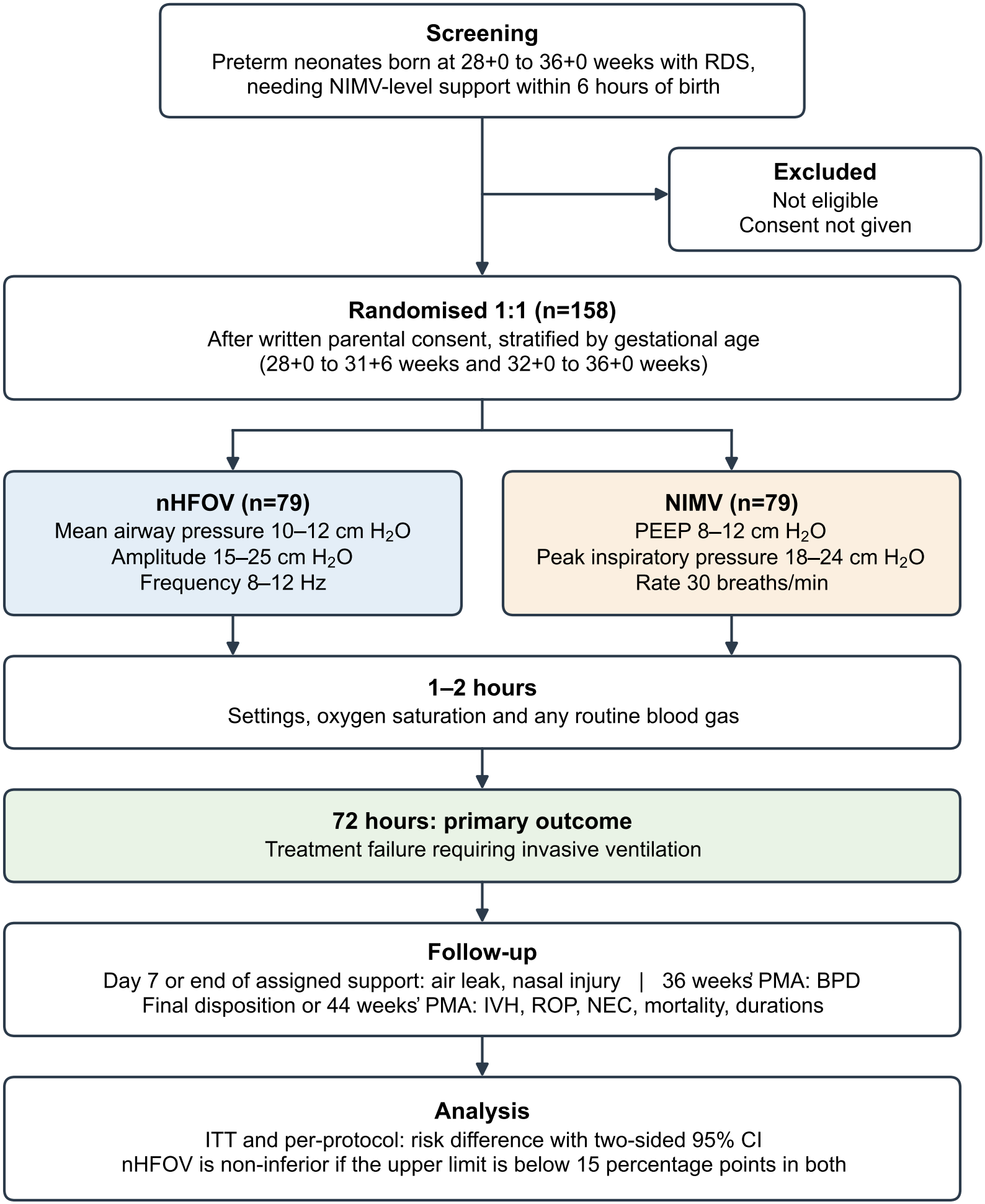
Planned flow of participants through the NOV-RDS trial. BPD, bronchopulmonary dysplasia; ITT, intention to treat; IVH, intraventricular haemorrhage; NEC, necrotising enterocolitis; nHFOV, nasal high-frequency oscillatory ventilation; NIMV, nasal intermittent mandatory ventilation; PEEP, positive end-expiratory pressure; PMA, postmenstrual age; RDS, respiratory distress syndrome; ROP, retinopathy of prematurity.

### Patient and public involvement

Feedback from the patients’ parents was incorporated into the trial design.

### Participants

Table 1 lists the eligibility criteria. RDS is diagnosed when respiratory distress starts within 6 hours of birth, at least two clinical signs are present, the chest radiograph shows bilateral ground-glass opacities, air bronchograms or both, and no other cause is identified. Respiratory distress is scored with the Silverman Andersen score, which rates five signs from 0 to 2 for a total of 0 to 10.[16]

**Table 1.** Eligibility criteria.

| **Criterion** | **Definition** |
|---|---|
| **Inclusion (all required)** |  |
| Gestational age | Born at 28+0 to 36+0 weeks, inborn or outborn, determined by first-trimester ultrasound, last menstrual period or Ballard score |
| RDS | Onset within 6 hours of birth; at least two of tachypnoea (≥60/min), grunting, retractions, nasal flaring and cyanosis; typical chest radiograph; no other cause identified |
| Need for NIMV-level support | Any of: Silverman Andersen score ≥4; FiO□ >0.30 on CPAP to maintain target saturation; pH <7.25 with pCO□ ≥55 mm Hg; decision of the clinical team based on presentation or oxygen or ventilatory requirement |
| Timing | Randomised within 6 hours of birth |
| Consent | Written informed consent from a parent or legal guardian |
| **Exclusion (any)** |  |
| Invasive ventilation | Intubated and receiving invasive mechanical ventilation at enrolment |
| Surfactant | Given by any method before randomisation, including before transfer |
| Congenital anomaly | Major anomaly affecting respiratory or cardiovascular physiology |

CPAP, continuous positive airway pressure; FiO□, fraction of inspired oxygen; NIMV, nasal intermittent mandatory ventilation; pCO□, partial pressure of carbon dioxide; RDS, respiratory distress syndrome.

### Recruitment and consent

Eligible neonates are recruited consecutively. Trained research staff approach parents or legal guardians and obtain written informed consent in Urdu or English before randomisation. A parent who cannot read or write receives the information in their preferred language in the presence of an impartial literate witness and gives a thumb impression that the witness countersigns. An interpreter is used for parents who understand neither language. If adequate understanding cannot be established within the enrolment window, the neonate is not enrolled. Clinical care is never delayed for consent.

From January to March 2026, about 26 potentially eligible neonates were admitted each month. After allowing for refusals and exclusions, we expect to enrol about 13 a month and to complete recruitment in 12 months.

### Randomisation, allocation concealment and blinding

An independent biostatistician generated the allocation sequence by computer, using permuted blocks stratified by gestational age at birth (28+0 to 31+6 weeks and 32+0 to 36+0 weeks). Allocations are held in sequentially numbered, opaque, sealed envelopes kept by staff who have no role in sequence generation or clinical decisions. The next envelope is opened only after eligibility is confirmed and consent is signed, and its number and time of opening are recorded. Recruiting staff have no access to the sequence.

Parents, clinicians and research staff cannot be blinded because the two modes use visibly different settings. To limit bias, treatment failure is judged against objective criteria, the radiologist grading cranial ultrasound scans and the assessor staging necrotising enterocolitis (NEC) are blinded where feasible, and the statistician analyses groups coded A and B until the primary analysis is complete.

### Interventions

Assigned support starts after randomisation, through a RAM cannula or Infant Flow generator, using a Medin CNO, SLE 5000, SLE 6000 or Fabian ventilator. Table 2 gives the settings. In both groups, support is adjusted to keep oxygen saturation (SpO□) between 90% and 95%, and the attending physician may adjust settings when clinically indicated.

**Table 2.**
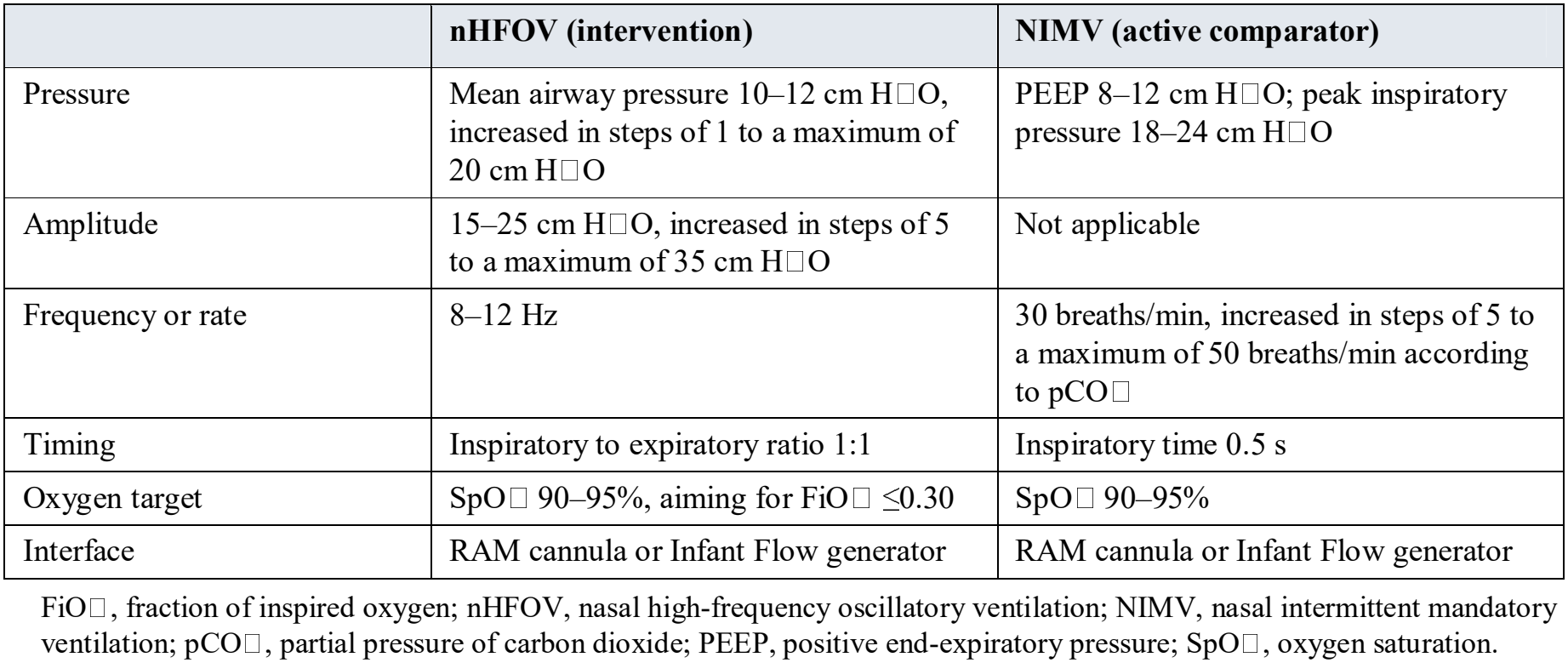
Trial interventions.

Support is weaned at the discretion of the clinical team or when all of the following are met, whichever comes first: SpO of 90% to 95% on a fraction of inspired oxygen (FiO□) of 0.25 or less; Silverman Andersen score of 3 or less; partial pressure of carbon dioxide (pCO□) of 50 mm Hg or less with pH of 7.30 or more; and no apnoea in the previous 4 hours. Infants who meet a failure criterion are intubated by the clinical team. Other care, including surfactant, caffeine, inotropes and antibiotics, follows unit practice and is recorded. Adherence is monitored by comparing the mode started with the mode allocated and by recording settings, crossover to the other mode and the reason support stopped.

### Outcomes

#### Primary outcome

The primary outcome is treatment failure, defined as invasive mechanical ventilation within 72 hours of randomisation for any of the following:

□ pH below 7.20 with pCO□ above 60 mm Hg on two blood gases at least 30 minutes apart

□ SpO□ below 90% with FiO□ above 0.60 for at least 15 minutes on maximal non-invasive settings

□ one or more episodes of apnoea requiring bag-mask ventilation

□ a Silverman Andersen score of 7 or more on maximal non-invasive settings

□ haemodynamic instability requiring inotropes, secondary to respiratory failure

□ the physician’s decision to intubate for clinical reasons, with written justification.

#### Secondary and other outcomes

Table 3 defines the secondary, other clinical and safety outcomes with their assessment windows. BPD, IVH and ROP are assessed only in the gestational age or birthweight groups that undergo these assessments in routine care. No scans, eye examinations or blood samples are done solely for the trial.

**Table 3.**
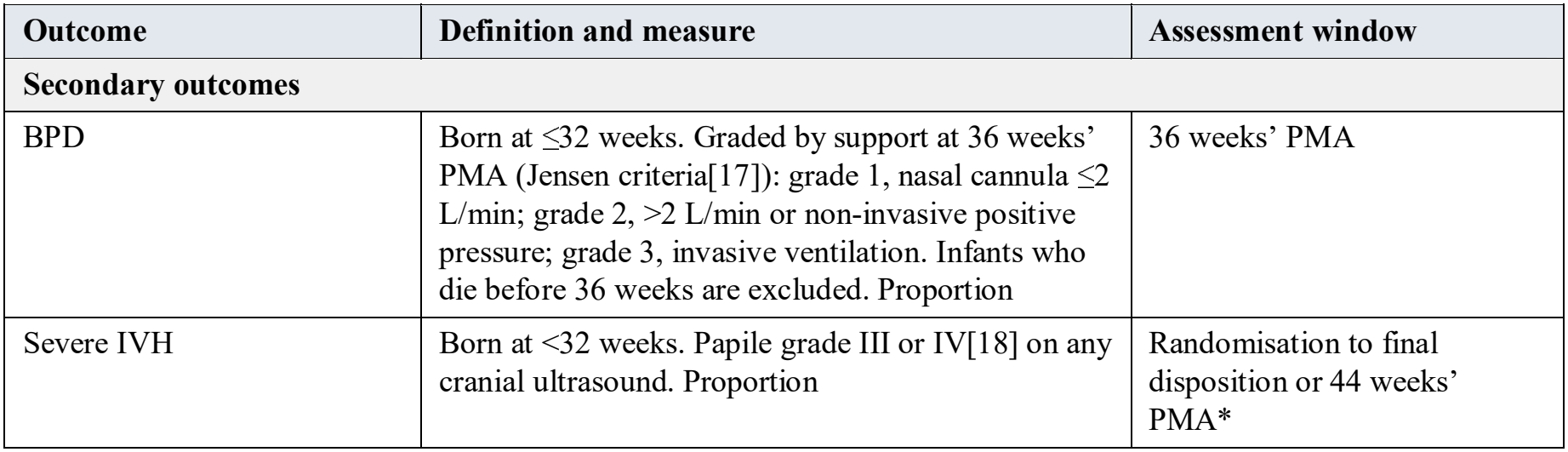
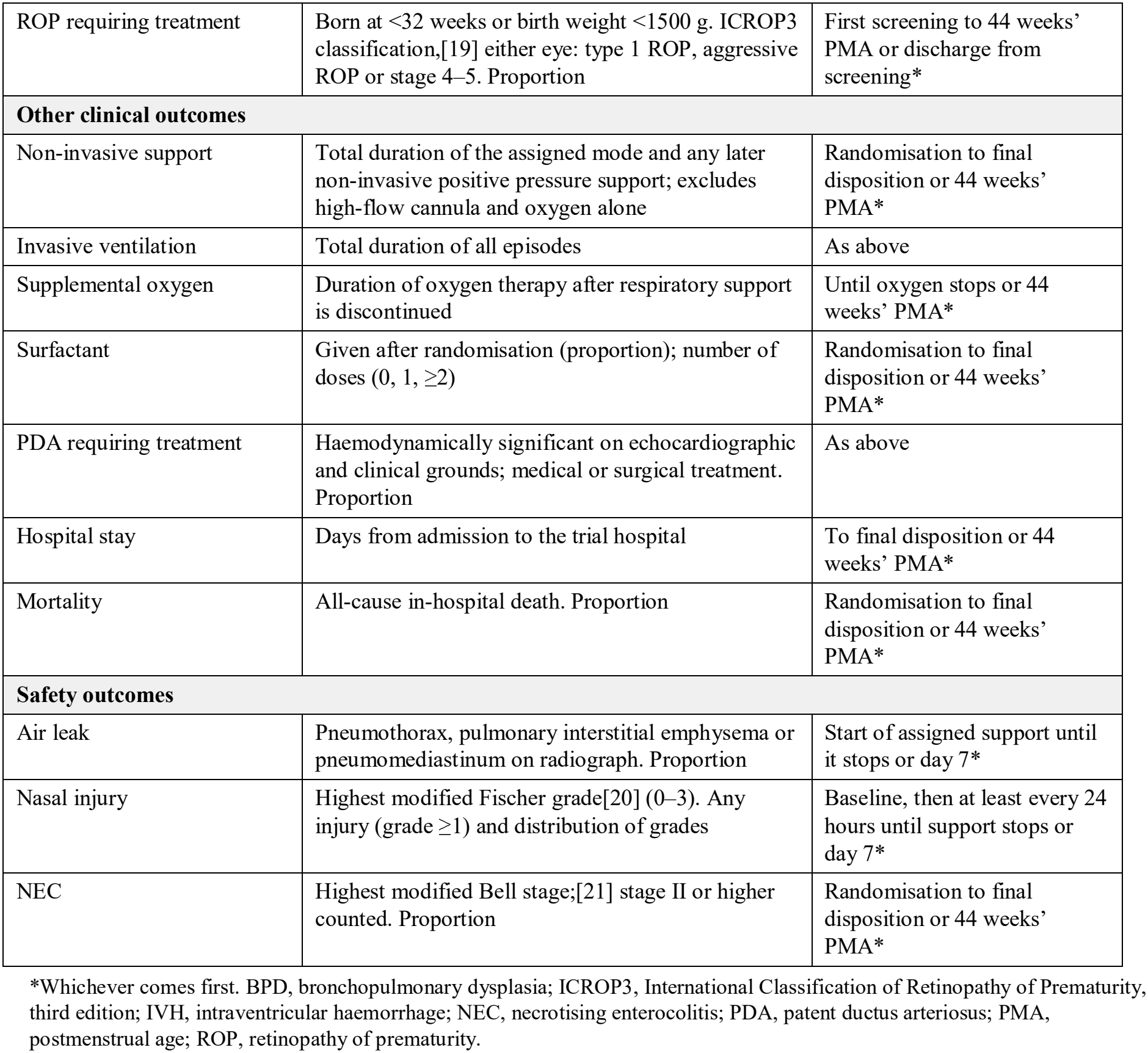
Secondary, other clinical and safety outcomes.

| **Outcome** | **Definition and measure** | **Assessment window** |
|---|---|---|
| **Secondary outcomes** |  |  |
| BPD | Born at ≤32 weeks. Graded by support at 36 weeks’ PMA (Jensen criteria[17]): grade 1, nasal cannula ≤2 L/min; grade 2, >2 L/min or non-invasive positive pressure; grade 3, invasive ventilation. Infants who die before 36 weeks are excluded. Proportion | 36 weeks’ PMA |
| Severe IVH | Born at <32 weeks. Papile grade III or IV[18] on any cranial ultrasound. Proportion | Randomisation to final disposition or 44 weeks’ PMA* |
| ROP requiring treatment | Born at <32 weeks or birth weight <1500 g. ICROP3 classification,[19] either eye: type 1 ROP, aggressive ROP or stage 4–5. Proportion | First screening to 44 weeks’ PMA or discharge from screening* |
| **Other clinical outcomes** |  |  |
| Non-invasive support | Total duration of the assigned mode and any later non-invasive positive pressure support; excludes high-flow cannula and oxygen alone | Randomisation to final disposition or 44 weeks’ PMA* |
| Invasive ventilation | Total duration of all episodes | As above |
| Supplemental oxygen | Duration of oxygen therapy after respiratory support is discontinued | Until oxygen stops or 44 weeks’ PMA* |
| Surfactant | Given after randomisation (proportion); number of doses (0, 1, ≥2) | Randomisation to final disposition or 44 weeks’ PMA* |
| PDA requiring treatment | Haemodynamically significant on echocardiographic and clinical grounds; medical or surgical treatment. Proportion | As above |
| Hospital stay | Days from admission to the trial hospital | To final disposition or 44 weeks’ PMA* |
| Mortality | All-cause in-hospital death. Proportion | Randomisation to final disposition or 44 weeks’ PMA* |
| **Safety outcomes** |  |  |
| Air leak | Pneumothorax, pulmonary interstitial emphysema or pneumomediastinum on radiograph. Proportion | Start of assigned support until it stops or day 7* |
| Nasal injury | Highest modified Fischer grade[20] (0–3). Any injury (grade ≥1) and distribution of grades | Baseline, then at least every 24 hours until support stops or day 7* |
| NEC | Highest modified Bell stage;[21] stage II or higher counted. Proportion | Randomisation to final disposition or 44 weeks’ PMA* |

\*Whichever comes first. BPD, bronchopulmonary dysplasia; ICROP3, International Classification of Retinopathy of Prematurity, third edition; IVH, intraventricular haemorrhage; NEC, necrotising enterocolitis; PDA, patent ductus arteriosus; PMA, postmenstrual age; ROP, retinopathy of prematurity.

#### Desirability of outcome ranking

As an exploratory analysis, we will use desirability of outcome ranking (DOOR), which combines benefit and harm in one ordinal outcome.[22] Each infant is assigned the worst rank that applies (table 4).

**Table 4.**
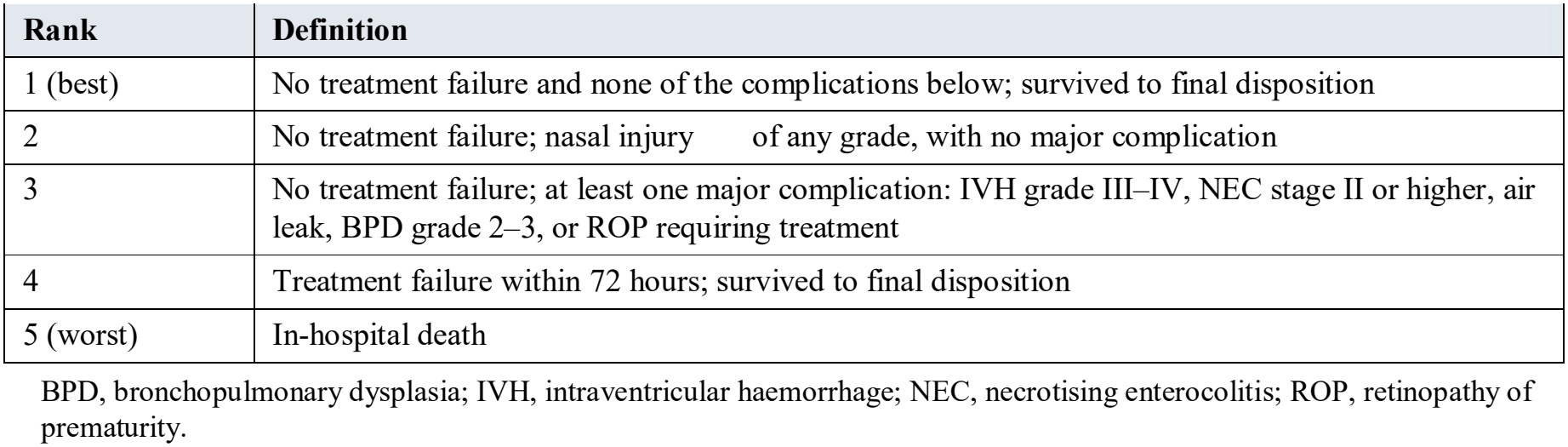
Desirability of outcome ranking.

| **Rank** | **Definition** |
|---|---|
| 1 (best) | No treatment failure and none of the complications below; survived to final disposition |
| 2 | No treatment failure; nasal injury of any grade, with no major complication |
| 3 | No treatment failure; at least one major complication: IVH grade III–IV, NEC stage II or higher, air leak, BPD grade 2–3, or ROP requiring treatment |
| 4 | Treatment failure within 72 hours; survived to final disposition |
| 5 (worst) | In-hospital death |

BPD, bronchopulmonary dysplasia; IVH, intraventricular haemorrhage; NEC, necrotising enterocolitis; ROP, retinopathy of prematurity.

### Data collection and participant timeline

Table 5 shows the schedule of enrolment, interventions and assessments. Baseline data include birth and maternal characteristics, admission details and respiratory status at randomisation. Support, settings, SpO□ and any routine blood gas are recorded 1 to 2 hours after randomisation, when support is expected to have stabilised, and again at 72 hours in every infant, including those with treatment failure. A bedside nurse trained in the assessment grades nasal injury at least every 24 hours. Infants who stop the assigned mode or cross over are followed in the same way. Outcomes after discharge are collected at routine outpatient visits or by teleconsultation. Staff are trained in trial procedures and outcome assessment before they collect data, and equipment calibration records are reviewed quarterly.

**Table 5.** Schedule of enrolment, interventions and assessments.

|  | **Enrolment (≤6 h of birth)** | **1–2 h** | **72 h** | **Until support stops or day 7** | **36 weeks’ PMA** | **Final disposition or 44 weeks’ PMA** |
|---|---|---|---|---|---|---|
| **Enrolment** |  |  |  |  |  |  |
| Eligibility and consent | X |  |  |  |  |  |
| Baseline characteristics | X |  |  |  |  |  |
| Randomisation | X |  |  |  |  |  |
| **Intervention** |  |  |  |  |  |  |
| nHFOV or NIMV | X | X | X | X |  |  |
| **Assessments** |  |  |  |  |  |  |
| Support mode and FiO□ | X | X | X |  |  |  |
| Ventilator settings and SpO□ |  | X | X |  |  |  |
| Date and reason support stopped |  |  |  | X |  |  |
| Blood gas (routine samples only) |  | X | X | X |  |  |
| Silverman Andersen score | X |  | † |  |  |  |
| Treatment failure |  | ↔ | X |  |  |  |
| Nasal injury | X | ↔ | ↔ | X |  |  |
| Air leak |  | ↔ | ↔ | X |  |  |
| BPD |  |  |  |  | X |  |
| IVH, NEC, PDA and mortality |  |  |  |  |  | X |
| ROP‡ |  |  |  |  |  | X |
| Durations of support and stay |  |  |  |  |  | X |
| Adverse events |  | ↔ | ↔ | ↔ | ↔ | X |

Times are from randomisation. X, assessed at this point; ↔, monitored continuously. †Repeated at the time of treatment failure if the score is the failure criterion. ‡May continue at routine outpatient visits after discharge. BPD, bronchopulmonary dysplasia; FiO□, fraction of inspired oxygen; IVH, intraventricular haemorrhage; NEC, necrotising enterocolitis; nHFOV, nasal high-frequency oscillatory ventilation; NIMV, nasal intermittent mandatory ventilation; PDA, patent ductus arteriosus; PMA, postmenstrual age; ROP, retinopathy of prematurity; SpO□, oxygen saturation.

### Data management

Trained research assistants enter data directly into a REDCap electronic case report form[23, 24] hosted by the Aga Khan University, using individual password-protected accounts. The form calculates eligibility, ages, time intervals, total scores and the DOOR rank, and flags out-of-range values, contradictory answers and times outside the assessment windows. Participants are identified by a study number, and identifying information other than date of birth is stored separately with restricted access. Investigators resolve queries raised by regular consistency checks, and source data are verified for a random 10% of participants. Data will be kept for 25 years.

### Sample size

We assumed that treatment failure would occur in 30% of the NIMV group and 24% of the nHFOV group, a relative reduction of 20%. With a non-inferiority margin of 15 percentage points, a one-sided α of 0.025 and 80% power, 71 infants per group are needed. Allowing for 10% attrition, we will enrol 79 per group (158 in total). The assumed reduction reflects 72-hour ventilation rates of 31.6% with nHFOV and 40% with NIMV in the Indian rescue trial.[12] We chose a lower control-group rate because that trial enrolled infants in whom CPAP had already failed. The estimate rests on a small trial, and power depends on it: if failure were truly 30% in both groups, 71 infants per group would give about 50% power.

The margin is the largest increase in treatment failure that the investigators considered clinically acceptable. It is stricter than the 20% margin used in a recent trial of nHFOV and CPAP.[9]

### Statistical analysis

Baseline characteristics will be summarised by group without significance testing. The primary analysis follows the intention-to-treat principle: all randomised infants are analysed in the group to which they were allocated. We will estimate the risk difference in treatment failure (nHFOV minus NIMV) with a two-sided 95% CI, using the Newcombe score method without continuity correction.[25] nHFOV will be non-inferior if the upper confidence limit is below 15 percentage points. Because intention-to-treat analysis can favour non-inferiority when adherence is poor, a per-protocol analysis will include only infants who adhered to the allocated intervention, and we will conclude non-inferiority only if both analyses agree.[26, 27]

Categorical secondary outcomes will be compared with the χ² test and reported as RRs with 95% CIs. Continuous outcomes will be compared with the t test or Mann-Whitney U test, according to their distribution, and reported as mean or median differences with 95% CIs. Logistic regression will estimate adjusted odds ratios for treatment failure, with gestational age, birth weight, antenatal steroid exposure, small for gestational age status, Silverman Andersen score and FiO at randomisation, and place of birth as covariates. If there are fewer than 10 events per variable, we will use Firth’s penalised likelihood.[28]

Prespecified subgroups are gestational age stratum, birth weight (<1000 g, 1000–1499 g and ≥1500 g), sex and antenatal steroid exposure, tested with interaction terms. Sensitivity analyses are the per-protocol analysis, a complete-case analysis, Firth regression for sparse outcomes, and repetition of the primary analysis under alternative assumptions about missing outcomes. For DOOR, we will estimate the probability that a randomly selected infant given nHFOV has a more desirable rank than one given NIMV, counting ties as half, with a 95% CI. Apart from the primary outcome, two-sided p values below 0.05 will be considered significant. The trial is not powered for secondary, subgroup or DOOR analyses, and we will treat them as exploratory. Analyses will use Python and R, with scripts and package versions documented.

### Data monitoring and interim analyses

An independent data and safety monitoring board (DSMB) has four members: a neonatologist, a biostatistician, a community health scientist and a chair. None has a role in recruitment or patient care, or a relevant conflict of interest. The DSMB will review safety data after about 25%, 50% and 75% of planned enrolment, and may meet at any time if a concern arises. These reviews will not assess efficacy or futility, so the final significance level is not adjusted. The DSMB may recommend changing, suspending or stopping the trial if:

□ all-cause in-hospital mortality reaches 25% in either group

□ there is an unexpected imbalance in mortality between groups, even below that threshold

□ major morbidity is at least 30% higher (relative increase) in one group than in the other

□ an unexpected serious adverse event is judged to be caused by the intervention and poses an unacceptable risk.

### Harms

An adverse event is any unfavourable medical occurrence from randomisation to final hospital disposition, whether or not it is related to the intervention. An adverse reaction is an event reasonably considered related to the assigned support. Air leak, nasal injury and NEC are assessed systematically; other events, such as haemodynamic compromise and pulmonary haemorrhage, are recorded as they occur. For each event we record onset, severity, relationship to the intervention, management and outcome. Serious adverse events are reported within 24 hours of awareness and followed until they resolve.

## Ethics and dissemination

The Aga Khan University Ethical Review Committee approved the trial (project 13551). The trial is conducted in accordance with the 2024 Declaration of Helsinki[29] and the International Council for Harmonisation guideline for good clinical practice E6(R3).[30] Both modes are already part of routine care in our unit, so taking part adds little risk beyond that care. Parents may withdraw consent at any time without affecting their infant’s treatment. Data already collected will be retained for the intention-to-treat analysis unless the parents ask for them to be deleted. Protocol amendments will be submitted to the committee for approval before they are implemented and updated on the trial registry.

We will submit the results for publication in a peer-reviewed journal whatever their direction or significance, following the CONSORT 2025 statement[31] and its extension for non-inferiority trials.[26] We will also report aggregate results on ClinicalTrials.gov and use them to develop a respiratory support protocol for our unit. Individual participant data will not be shared, because the participants are vulnerable neonates and no formal data-sharing framework is in place.

## Discussion

NOV-RDS will compare two modes of primary non-invasive support that are used in similar infants but have rarely been compared directly. Its strengths include concealed, stratified allocation, objective failure criteria, a requirement for the intention-to-treat and per-protocol analyses to agree, and independent safety monitoring.

The trial has limitations. It is conducted at one centre, which limits generalisability. Clinicians are not blinded, and one failure criterion relies on the physician’s judgement, although it requires written justification. The sample size assumes that nHFOV performs somewhat better than NIMV, so the trial may be inconclusive if the two modes are equally effective; an earlier Pakistani trial observed more ventilation with nHFOV, although the difference was not significant.[13] A margin of 15 percentage points is wide and was based mainly on clinical judgement. Mean airway pressure is not matched between groups, so any difference may partly reflect the pressure delivered. The gestational age range is broad, and the trial is not powered for morbidity or subgroup comparisons. Neurodevelopment will not be assessed. Even so, the results should give clinicians and guideline developers direct evidence on a choice that now rests largely on preference.

## Supporting information

ERC Approval

SPIRIT Checklist

## Data Availability

No results are reported in this protocol. Individual participant data from the trial will not be shared; aggregate results will be published and posted on ClinicalTrials.gov.

## Acknowledgements

We thank the biomedical engineering department of the Aga Khan University Hospital for technical help.

## Contributors

HN: conceptualisation, methodology, investigation, project administration, writing – original draft, writing – review and editing. ASH: conceptualisation, methodology, project administration, supervision of all stages of the work, writing – review and editing. AR: methodology (sample size and statistical analysis plan), writing – review and editing. NH: methodology, investigation, writing – review and editing. MS: methodology, literature review, software and data curation (REDCap case report form), writing – original draft, writing – review and editing. HS: literature review, software and data curation (REDCap case report form), writing – original draft, writing – review and editing. All authors approved the final version. ASH is the guarantor.

## Patient consent for publication

Not applicable.

## Ethics approval

This study involves human participants and was approved by the Aga Khan University Ethical Review Committee (project 13551). Parents or legal guardians give written informed consent before their infant takes part.

## Supplemental material

Online supplemental file 1: SPIRIT 2025 checklist.

