## Supplementary material for "Nasal high-frequency oscillatory ventilation versus nasal intermittent mandatory ventilation as primary respiratory support in preterm neonates with respiratory distress syndrome (NOV-RDS): protocol for a single-centre, open-label, non-inferiority randomised controlled trial": ERC Approval

آغا خان یونیورسٹی

THE AGA KHAN UNIVERSITY

07-Nov-2026

Dr. ALI SHABBIR HUSSAIN
Department of Paediatrics and Child Health
Aga Khan University
Karachi

Dear Dr. ALI SHABBIR HUSSAIN,

2026-13551-44428**.** ALI SHABBIR HUSSAIN**:** Non Invasive High Frequency Oscillatory Ventilation (nHFOV) versus Nasal Intermittent Mandatory Ventilation (NIMV) as Primary Respiratory Support in Preterm Neonates with Respiratory Distress Syndrome: A Non Inferiority Randomized Controlled Trial

Thank you for submitting your application for ethical approval regarding the above mentioned study.

Your study was reviewed and discussed in ERC meeting. There were no major ethical issues. The study was given an approval for a period of one year with effect from 07-Nov-2026. For further extension a request must be submitted along with the annual report.

List of document(s) approved with this submission.

| Submission Document Name | Submission Document Date | Submission Document Version |
| --- | --- | --- |
| Dr Ali Shabbir Hussain-CITI Cert-June 2028 | 27-Jun-2025 | 1 |
| CMO letter | 07-Jul-2026 | 1 |
| CRF Primary Resp Support copy | 03-Jul-2026 | 1.1 |
| CTU Approval - NIMV | 27-Aug-2026 | 1 |
| citiCompletionCertificate_hafsah Naz | 09-Jun-2026 | 1 |
| noor citi (1) | 01-Apr-2026 | 1 |
| citiCompletionCertificate_Mubashir Hussain | 20-Nov-2025 | 1 |
| Citi Certificate Arjumand Rizvi | 14-Dec-2023 | 1 |
| Affidavit counter signed | 13-Jul-2026 | 1 |
| nHFOV vs NIMV in treatment of RDS RCT 1.2 version | 22-Oct-2026 | 1.2 |
| nHFOV vs NIMV as treatment of RDS version 1.2 consent | 22-Oct-2026 | 1.2 |
| urdu_consent_1.2 version nHFOV vs NIMV | 22-Oct-2026 | 1.2 |
| ERC response sheet RDS protocol.docx version 1.2 | 22-Oct-2026 | 1.1 |

Any changes in the protocol or extension in the period of study should be notified to the Committee for prior approval. All informed consents should be retained for future reference.

Please ensure that all the national and institutional requirements are met.

Thank you.

Sincerely,

Dr. Nosheen Nasir

Chairperson
Ethics Review Committee
