## Supplementary material for "Nasal high-frequency oscillatory ventilation versus nasal intermittent mandatory ventilation as primary respiratory support in preterm neonates with respiratory distress syndrome (NOV-RDS): protocol for a single-centre, open-label, non-inferiority randomised controlled trial": SPIRIT Checklist

SPIRIT 2025 checklist: NOV-RDS trial protocol

Online supplemental file 1. Locations refer to section headings, tables and figures in the manuscript, because page numbers change during production.

| **Item** | **Topic** | **Checklist item** | **Where addressed** |
| --- | --- | --- | --- |
| **Administrative information** | | | |
| 1a | Title and structured summary | Title stating the trial design, population, and interventions, with identification as a protocol | Title |
| 1b | Title and structured summary | Structured summary of trial design and methods, including items from the World Health Organization Trial Registration Data Set | Abstract; full WHO data set on ClinicalTrials.gov (NCT07837141) |
| 2 | Protocol version | Version date and identifier | Version 1.2, 22 October 2026 (full protocol can be supplied to the editor) |
| 3a | Roles and responsibilities | Names, affiliations, and roles of protocol contributors | Title page; Contributors |
| 3b | Roles and responsibilities | Name and contact information for the trial sponsor | Title page (corresponding author); Funding |
| 3c | Roles and responsibilities | Role of trial sponsor and funders in design, conduct, analysis, and reporting of trial; including any authority over these activities | Funding (no external funder) |
| 3d | Roles and responsibilities | Composition, roles, and responsibilities of the coordinating site, steering committee, endpoint adjudication committee, data management team, and other individuals or groups overseeing the trial, if applicable | Data management; Data monitoring and interim analyses. No separate steering committee is described in the protocol |
| **Open science** | | | |
| 4 | Trial registration | Name of trial registry, identifying number (with URL), and date of registration. If not yet registered, name of intended registry | Abstract; NCT07837141, first posted 23 September 2026, before recruitment began on 10 November 2026 |
| 5 | Protocol and statistical analysis plan | Where the trial protocol and statistical analysis plan can be accessed | This article; the full protocol can be supplied to the editor |
| 6 | Data sharing | Where and how the individual de-identified participant data (including data dictionary), statistical code, and any other materials will be accessible | Ethics and dissemination; Data availability statement (individual data will not be shared) |
| 7a | Funding and conflicts of interest | Sources of funding and other support (eg, supply of drugs) | Funding |
| 7b | Funding and conflicts of interest | Financial and other conflicts of interest for principal investigators and steering committee members | Competing interests |
| 8 | Dissemination policy | Plans to communicate trial results to participants, healthcare professionals, the public, and other relevant groups (eg, reporting in trial registry, plain language summary, publication) | Ethics and dissemination |
| **Introduction** | | | |
| 9a | Background and rationale | Scientific background and rationale, including summary of relevant studies (published and unpublished) examining benefits and harms for each intervention | Introduction |
| 9b | Background and rationale | Explanation for choice of comparator | Introduction (final paragraph) |
| 10 | Objectives | Specific objectives related to benefits and harms | Objectives |
| **Methods: Patient and public involvement, trial design** | | | |
| 11 | Patient and public involvement | Details of, or plans for, patient or public involvement in the design, conduct, and reporting of the trial | Patient and public involvement |
| 12 | Trial design | Description of trial design including type of trial (eg, parallel group, crossover), allocation ratio, and framework (eg, superiority, equivalence, non-inferiority, exploratory) | Trial design and setting |
| **Methods: Participants, interventions, and outcomes** | | | |
| 13 | Trial setting | Settings (eg, community, hospital) and locations (eg, countries, sites) where the trial will be conducted | Trial design and setting |
| 14a | Eligibility criteria | Eligibility criteria for participants | Participants; table 1 |
| 14b | Eligibility criteria | If applicable, eligibility criteria for sites and for individuals who will deliver the interventions (eg, surgeons, physiotherapists) | Single site; no separate criteria for those delivering the intervention |
| 15a | Intervention and comparator | Intervention and comparator with sufficient details to allow replication including how, when, and by whom they will be administered. If relevant, where additional materials describing the intervention and comparator (eg, intervention manual) can be accessed | Interventions; table 2 |
| 15b | Intervention and comparator | Criteria for discontinuing or modifying allocated intervention/comparator for a trial participant (eg, drug dose change in response to harms, participant request, or improving/worsening disease) | Interventions (weaning, intubation and physician adjustment) |
| 15c | Intervention and comparator | Strategies to improve adherence to intervention/comparator protocols, if applicable, and any procedures for monitoring adherence (eg, drug tablet return, sessions attended) | Interventions (adherence monitoring) |
| 15d | Intervention and comparator | Concomitant care that is permitted or prohibited during the trial | Interventions (other care) |
| 16 | Outcomes | Primary and secondary outcomes, including the specific measurement variable (eg, systolic blood pressure), analysis metric (eg, change from baseline, final value, time to event), method of aggregation (eg, median, proportion), and time point for each outcome | Outcomes; table 3 |
| 17 | Harms | How harms are defined and will be assessed (eg, systematically, non-systematically) | Harms; table 3 |
| 18 | Participant timeline | Time schedule of enrolment, interventions (including any run-ins and washouts), assessments, and visits for participants. A schematic diagram is highly recommended (see fig 1) | Table 5; figure 1 |
| 19 | Sample size | How sample size was determined, including all assumptions supporting the sample size calculation | Sample size |
| 20 | Recruitment | Strategies for achieving adequate participant enrolment to reach target sample size | Recruitment and consent |
| **Methods: Assignment of interventions** | | | |
| **Randomisation:** | | | |
| 21a | Sequence generation | Who will generate the random allocation sequence and the method used | Randomisation, allocation concealment and blinding |
| 21b | Sequence generation | Type of randomisation (simple or restricted) and details of any factors for stratification. To reduce predictability of a random sequence, other details of any planned restriction (eg, blocking) should be provided in a separate document that is unavailable to those who enrol participants or assign interventions | Randomisation, allocation concealment and blinding (block details withheld) |
| 22 | Allocation concealment mechanism | Mechanism used to implement the random allocation sequence (eg, central computer/telephone; sequentially numbered, opaque, sealed containers), describing any steps to conceal the sequence until interventions are assigned | Randomisation, allocation concealment and blinding |
| 23 | Implementation | Whether the personnel who will enrol and those who will assign participants to the interventions will have access to the random allocation sequence | Randomisation, allocation concealment and blinding |
| 24a | Blinding | Who will be blinded after assignment to interventions (eg, participants, care providers, outcome assessors, data analysts) | Randomisation, allocation concealment and blinding |
| 24b | Blinding | If blinded, how blinding will be achieved and description of the similarity of interventions | Randomisation, allocation concealment and blinding (groups coded A and B for analysis) |
| 24c | Blinding | If blinded, circumstances under which unblinding is permissible, and procedure for revealing a participant’s allocated intervention during the trial | Not applicable: treating clinicians know the allocation |
| **Methods: Data collection, management, and analysis** | | | |
| 25a | Data collection methods | Plans for assessment and collection of trial data, including any related processes to promote data quality (eg, duplicate measurements, training of assessors) and a description of trial instruments (eg, questionnaires, laboratory tests) along with their reliability and validity, if known. Reference to where data collection forms can be accessed, if not in the protocol | Data collection and participant timeline; Data management |
| 25b | Data collection methods | Plans to promote participant retention and complete follow-up, including list of any outcome data to be collected for participants who discontinue or deviate from intervention protocols | Data collection and participant timeline |
| 26 | Data management | Plans for data entry, coding, security, and storage, including any related processes to promote data quality (eg, double data entry; range checks for data values). Reference to where details of data management procedures can be accessed, if not in the protocol | Data management |
| 27a | Statistical methods | Statistical methods used to compare groups for primary and secondary outcomes, including harms | Statistical analysis |
| 27b | Statistical methods | Definition of who will be included in each analysis (eg, all randomised participants), and in which group | Statistical analysis |
| 27c | Statistical methods | How missing data will be handled in the analysis | Statistical analysis (sensitivity analyses) |
| 27d | Statistical methods | Methods for any additional analyses (eg, subgroup and sensitivity analyses) | Statistical analysis |
| **Methods: Monitoring** | | | |
| 28a | Data monitoring committee | Composition of data monitoring committee (DMC); summary of its role and reporting structure; statement of whether it is independent from the sponsor and funder; conflicts of interest and reference to where further details about its charter can be found, if not in the protocol. Alternatively, an explanation of why a DMC is not needed | Data monitoring and interim analyses |
| 28b | Data monitoring committee | Explanation of any interim analyses and stopping guidelines, including who will have access to these interim results and make the final decision to terminate the trial | Data monitoring and interim analyses |
| 29 | Trial monitoring | Frequency and procedures for monitoring trial conduct. If there is no monitoring, give explanation | Data management (consistency checks; source data verification in 10%) |
| **Ethics** | | | |
| 30 | Research ethics approval | Plans for seeking research ethics committee/institutional review board approval | Ethics and dissemination |
| 31 | Protocol amendments | Plans for communicating important protocol modifications to relevant parties | Ethics and dissemination |
| 32a | Consent or assent | Who will obtain informed consent or assent from potential trial participants or authorised proxies, and how | Recruitment and consent |
| 32b | Consent or assent | Additional consent provisions for collection and use of participant data and biological specimens in ancillary studies, if applicable | Not applicable: no biological specimens or ancillary studies |
| 33 | Confidentiality | How personal information about potential and enrolled participants will be collected, shared, and maintained in order to protect confidentiality before, during, and after the trial | Data management |
| 34 | Ancillary and post-trial care | Provisions, if any, for ancillary and post-trial care, and for compensation to those who suffer harm from trial participation | N/A |

Checklist wording from Chan A-W, Boutron I, Hopewell S, *et al*. SPIRIT 2025 statement: updated guideline for protocols of randomised trials. *BMJ* 2025;389:e081477 (CC BY 4.0).
